# Progress Towards Sustainable Development Goal 3 in Ghana: Analysis of Maternal, Neonatal and Child Health Indicators, 2019-2023

**DOI:** 10.64898/2026.12.14.26370493

**Authors:** Albert Dayor Piersson, Jeffrey Amlalo, Sarah Teiko Quartei, Gilbertson Allorsey, Aquel Rene Lopez

## Abstract

The reduction of maternal, adolescent, and child mortality remains one of the most closely watched markers of health system performance worldwide, and it sits at the centre of Sustainable Development Goal (SDG) 3. This study compared institutional maternal, neonatal, and under-5 mortality; skilled birth attendance; malaria case-fatality; midwifery density; and childhood stunting, sourced from Ghana’s Ministry of Health Holistic Assessment Reports, against WHO benchmarks and SDG 3.1/3.2 thresholds. Skilled birth attendance rose from 61.7% to a 2021 peak of 66.5% before declining to 64.2% by 2023, with no region approaching WHO’s 90% target. Institutional maternal mortality showed no consistent decline (96.8→89.2 per 100,000 live births), remaining far above the SDG 3.1 threshold of < 70, though twelve of sixteen regions improved. Neonatal mortality declined fairly consistently (6.62→4.94 per 1,000 live births) with narrowing regional dispersion by 2023, whereas under-5 mortality showed no net national improvement and persistently high regional inequality. Malaria case-fatality roughly halved nationally, yet regional dispersion more than doubled, with one region deteriorating sharply against the broader trend. Midwife density appeared to more than double from 2019 to 2021, though this coincided with the first disaggregated reporting of six newly created regions, complicating causal interpretation. Stunting declined most consistently of all indicators (>50% reduction) without narrowing regional inequality. Across nearly every indicator, national aggregates masked substantial and often divergent regional trajectories, with Greater Accra and Ashanti recurrently underperforming despite concentrated health infrastructure, while several newly created regions showed data limitations affecting interpretation. These findings suggest Ghana’s aggregate progress toward SDG 3 obscures persistent, indicator-specific regional inequities that routine national reporting, as currently structured, is not structured to capture. This underscores the need for disaggregated, equity-focused monitoring frameworks to achieve the SDG’s “leave no one behind” principle by 2030.

## Introduction

The reduction of maternal, adolescent, and child mortality remains one of the most closely watched markers of health system performance worldwide, and it sits at the centre of Sustainable Development Goal (SDG) 3, “Ensure healthy lives and promote well-being for all at all ages.” SDG target 3.1 specifically commit the international community to reducing the global maternal mortality ratio (MMR) to fewer than 70 per 100,000 live births [1]. On the other hand, target 3.2 highlights to ending preventable deaths of newborns and children under five, with all countries aiming for neonatal mortality of at most 12 per 1,000 live births and under-five mortality to at least 25 per 1,000 live births, by 2030 [1]. These targets extend, and in some respects sharpen, the unfinished agenda of the preceding Millennium Development Goals, under which sub-Saharan Africa as a region fell short of its maternal and child survival benchmarks despite measurable gains [2]. Ghana was among the countries whose progress, while real, was insufficient to meet the 2015 MDG targets, and the country carried this shortfall directly into its national SDG-era health planning.

Ghana’s own trajectory illustrates both the promise and the fragility of this progress. Between 2000 and 2023, both MMR and maternal deaths demonstrated an overall declining trend, with MMR falling consistently from 472 to 234 per 100,000 live births [3]. However, this is still four to five times above the SDG 3.1 threshold [1] and far from the single-digit ratios seen in high-resource health systems [4]. Maternal deaths decreased from 3,331 to 2,083 [3]; however, this reduction was less pronounced and showed minor fluctuations between 2005 and 2010. Parliamentary and health-service commentary in Ghana has echoed this concern, describing recent annual institutional maternal death counts that remain persistent rather than declining [5]. Skilled birth attendance, midwifery density, and childhood stunting are recognised as upstream determinants of this mortality picture.

To monitor its own performance against these commitments, Ghana’s Ministry of Health, through the Ghana Health Service and its sector-wide review architecture, produces an annual Holistic Assessment Report evaluating the Health Sector Medium-Term Development Plan against a set of numbered policy objectives [1,6]. Policy Objective Two of this framework is dedicated explicitly to reducing avoidable maternal, adolescent, and child deaths and disabilities, and the corresponding annual report presents a rich, regionally disaggregated evidence base tracked as a multi-year trend. This is, in principle, exactly the kind of granular, sub-national, time-series evidence that global health governance bodies call for, and it should offer a uniquely detailed lens on where Ghana stands relative to its SDG commitments.

In practice, however, this national reporting system operates largely in parallel to, rather than in active dialogue with, the estimation systems maintained by the World Health Organization and its inter-agency partners. These global estimates and Ghana’s institutionally reported figures are seldom placed side by side in the same analysis, even though they purport to describe the same underlying phenomena over the same time period. This creates a structural blind spot as policymakers relying solely on the national Holistic Assessment Report may draw more optimistic conclusions than external observers relying on WHO-modelled series.

In this study, we undertake a comparative case-study analysis that places Ghana’s 2019-2023 Holistic Assessment Report indicators for Policy Objective Two alongside the corresponding WHO and inter-agency global estimates for the same period where available. In doing so, we aim to (i) quantify the extent and direction of divergence between nationally reported and internationally modelled indicators; (ii) identify which regions of Ghana show the widest gaps between local reporting and global benchmarking; and (iii) assess how far, and how consistently, Ghana’s reported trajectory is tracking toward the SDG 3.1 and 3.2 thresholds. By situating a single country’s routine health information system output within the broader architecture of global health accountability, this study offers a replicable template for other African countries whose national reporting, however comprehensive, is rarely reconciled with the estimates that ultimately shape international assessments of SDG progress.

## Methodology

### Study design

This is a comparative, documentary-based case study using a retrospective trend-comparison design. It does not involve primary data collection from human participants; rather, it synthesises a secondary, publicly available, aggregate health-indicator data covering a five-year window, 2019 to 2023. Data were accessed from 25^th^ July – 18^th^ September, 2026.

### Data sources

The main source was from the Ghana’s national data stream, drawn from the Ministry of Health’s 2023 Holistic Assessment Report of the Health Sector Programme of Work, publicly available on the Ministry’s website [6]. It was supplemented where necessary and available by the corresponding annual reports for intervening years to complete the 2019-2023 series. From this source we extracted the national-level trend figure for maternal healthcare service, performance score for Policy Objective Two and regional aggregated for skilled birth attendance, institutional maternal mortality per 100,000 live births, institutional neonatal deaths per 1,000 live births, institutional under-five mortality, malaria under-five case-fatality trends, midwife-to-women-in-fertility-age ratios, and under-five stunting prevalence.

### Indicator mapping and data extraction

Each national indicator is mapped to its closest available WHO or inter-agency equivalent using a pre-specified concordance table that records the definition, denominator, and their modelled estimates (Table 1). Two reviewers independently extracted the values into a structured matrix organised by indicator, region, and year, cross-checking figures against the original tables and figures cited in the national report.

**Table 1.** Skilled birth attendance by skilled health personnel, 2019–2023.

| Year | Mean ± SD | 95% CI | CoV (%) | Max (region) | Min (region) | Range |
|---|---|---|---|---|---|---|
| 2019 | 61.67 ± 9.41 | 56.66, 66.68 | 15.2 | 79.1 | 46.1 | 33 |
| 2020 | 61.78 ± 9.43 | 56.75, 66.80 | 15.2 | 79.9 | 47.4 | 32.5 |
| 2021 | 66.45 ± 7.48 | 62.47, 70.43 | 11.3 | 81.8 | 52.0 | 29.8 |
| 2022 | 65.50 ± 7.06 | 61.74, 69.26 | 10.8 | 77.5 | 51.1 | 26.4 |
| 2023 | 64.19 ± 8.13 | 59.68, 68.53 | 12.6 | 78.5 (Upper East) | 48.2 | 30.3 |

### Data quality appraisal

Each data source is appraised against a brief adapted quality checklist covering completeness of the regional time series, transparency of denominators, and consistency of case definitions across years, informed by WHO’s own data quality assessment principles for administrative health data. This appraisal is reported narratively alongside the quantitative comparison rather than used to exclude any indicator, since the objective is to characterise, not adjudicate, discrepancies between reporting systems.

### Statistical Analysis

For each of the eight regionally disaggregated indicators (Tables 2–7 inclusive, and the composite Policy Objective Two performance score), descriptive statistics were computed across the sixteen administrative regions for each study year (2019–2023), including the mean, standard deviation (SD), 95% confidence interval (CI), coefficient of variation (CoV = SD/mean × 100), maximum (max), minimum (min), and range. Six regions - Ahafo, Bono East, North East, Oti, Savannah, and Western North - were originally recorded as ‘N/A’ rather than a numeric value for 2019 and 2020. This coincided with their formal establishment as new administrative regions following the December 2018 referendum [7]. These entries reflect the absence of a disaggregated regional reporting structure at that time rather than a confirmed absence of midwifery services. For statistical purposes, N/A values were coded as zero; this convention should not be interpreted as evidence that no skilled midwifery workforce existed in these areas prior to 2021.

**Table 2.** Institutional maternal mortality per 100,000 live births.

| **Year** | **Mean ± SD** | **95% CI** | **CoV (%)** | **Max (region)** | **Min (region)** | **Range** |
|---|---|---|---|---|---|---|
| 2019 | 96.81 ± 37.77 | 76.68, 116.93 | 39.0 | 155.9 | 34.88 | 121.02 |
| 2020 | 93.18 ± 27.88 | 78.32, 108.03 | 30.0 | 143.1 | 48.2 | 94.9 |
| 2021 | 95.46 ± 28.86 | 80.08, 110.83 | 30.3 | 163.7 | 37.5 | 126.2 |
| 2022 | 80.98 ± 37.62 | 60.93, 101.03 | 46.4 | 155.5 | 5.2 | 150.3 |
| 2023 | 89.16 ± 36.92 | 69.49, 108.83 | 41.4 | 167.5 | 30.7 | 136.8 |

**Table 3.** Institutional neonatal deaths per 1,000 live births.

| **Year** | **Mean ± SD** | **95% CI** | **CoV (%)** | **Max (region)** | **Min (region)** | **Range** |
|---|---|---|---|---|---|---|
| 2019 | 6.62 ± 2.71 | 5.18, 8.06 | 40.9 | 11.9 | 2.3 | 9.6 |
| 2020 | 6.35 ± 2.29 | 5.13, 7.57 | 36.5 | 10.2 | 2.7 | 7.5 |
| 2021 | 6.11 ± 2.36 | 4.85, 7.36 | 39.3 | 11.4 | 1.9 | 9.5 |
| 2022 | 5.47 ± 2.34 | 4.22, 6.72 | 41.8 | 10.4 | 2.2 | 8.2 |
| 2023 | 4.94 ± 1.44 | 4.18, 5.71 | 28.6 | 7.5 | 2.5 | 5.0 |

**Table 4.** Institutional under-5 mortality.

| **Year** | **Mean ± SD** | **95% CI** | **CoV (%)** | **Maximum** | **Minimum** | **Range** |
|---|---|---|---|---|---|---|
| 2019 | 10.34 ± 3.75 | 8.34, 12.33 | 36.27 | 17.0 | 4.6 | 12.4 |
| 2020 | 10.04 ± 3.13 | 8.37, 11.70 | 31.18 | 17.3 | 4.9 | 12.4 |
| 2021 | 10.36 ± 3.71 | 8.38, 12.33 | 35.81 | 18.8 | 5.5 | 13.3 |
| 2022 | 9.79 ± 3.46 | 7.94, 11.63 | 35.34 | 15.7 | 4.7 | 11.0 |
| 2023 | 10.83 ± 3.86 | 8.77, 12.89 | 35.64 | 19.6 | 4.6 | 15.0 |

**Table 5.** Trends in institutional malaria under-5 case fatality rate.

| **Year** | **Mean ± SD** | **95% CI** | **CoV (%)** | **Maximum** | **Minimum** | **Range** |
|---|---|---|---|---|---|---|
| 2019 | 0.12 ± 0.06 | 0.08, 0.15 | 50 | 0.24 | 0.01 | 0.23 |
| 2020 | 0.14 ± 0.07 | 0.10, 0.17 | 50 | 0.28 | 0.00 | 0.28 |
| 2021 | 0.11 ± 0.07 | 0.07, 0.15 | 64 | 0.25 | 0.02 | 0.23 |
| 2022 | 0.07 ± 0.06 | 0.04, 0.10 | 86 | 0.18 | 0.00 | 0.18 |
| 2023 | 0.07 ± 0.08 | 0.03, 0.12 | 114.29 | 0.34 | 0.00 | 0.34 |

**Table 6.** Trends in midwife per 1000 WIFA population.

| **Year** | **Mean ± SD** | **95% CI** | **CoV (%)** | **Maximum** | **Minimum** | **Range** |
|---|---|---|---|---|---|---|
| 2019 | 1.43 ± 1.30 | 0.73, 2.12 | 90.9 | 4.36 | 0.00 | 4.36 |
| 2020 | 1.46 ± 1.34 | 0.74, 2.17 | 91.78 | 4.51 | 0.00 | 4.51 |
| 2021 | 2.60 ± 0.64 | 2.26, 2.94 | 24.62 | 3.97 | 1.40 | 2.57 |
| 2022 | 3.09 ± 0.76 | 2.68, 3.50 | 24.60 | 4.53 | 1.77 | 2.76 |
| 2023 | 2.98 ± 0.72 | 2.60, 3.36 | 24.16 | 4.18 | 1.77 | 2.41 |

**Table 7.**
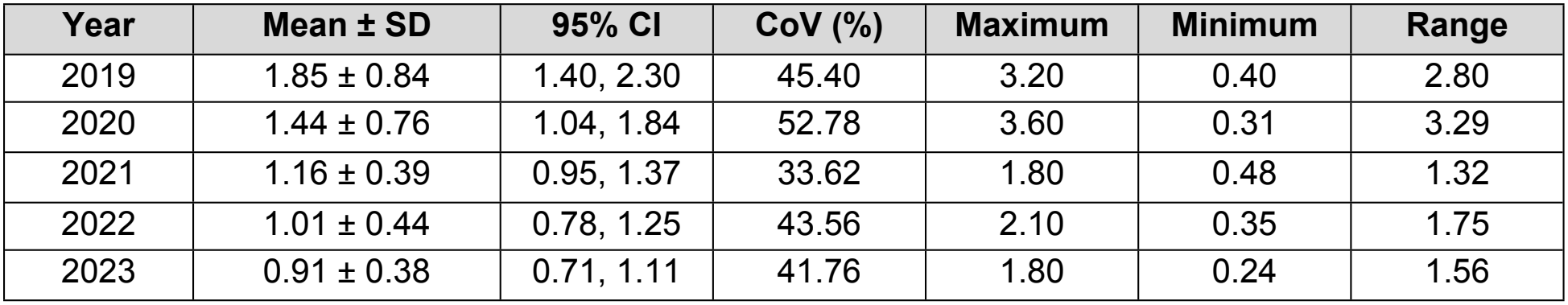
Stunting among children under-5 years.

| **Year** | **Mean ± SD** | **95% CI** | **CoV (%)** | **Maximum** | **Minimum** | **Range** |
|---|---|---|---|---|---|---|
| 2019 | 1.85 ± 0.84 | 1.40, 2.30 | 45.40 | 3.20 | 0.40 | 2.80 |
| 2020 | 1.44 ± 0.76 | 1.04, 1.84 | 52.78 | 3.60 | 0.31 | 3.29 |
| 2021 | 1.16 ± 0.39 | 0.95, 1.37 | 33.62 | 1.80 | 0.48 | 1.32 |
| 2022 | 1.01 ± 0.44 | 0.78, 1.25 | 43.56 | 2.10 | 0.35 | 1.75 |
| 2023 | 0.91 ± 0.38 | 0.71, 1.11 | 41.76 | 1.80 | 0.24 | 1.56 |

### Ethical considerations

This study was reviewed and approved by the Research Ethics Committee, School of Science, Technology and Health (reference: ETH2526-0528). As the study relied exclusively on secondary, publicly available, aggregate data published by the Ghana Ministry of Health and the World Health Organization, it did not involve identifiable human participants, and no primary data collection took place.

## Results

### Figure 1 Maternal healthcare services

**Figure 2A** shows that skilled birth attendance rose in most regions between 2019 and 2023, with the largest gains in Volta (46.1%→58.4%) and Oti (49.4%→62.1%), while Greater Accra recorded the steepest decline (57.1%→48.2%), leaving it the lowest-performing region nationally by 2023. In **Figure 2B**, according to WHO estimates, national skilled birth attendance coverage in Ghana rose steadily from 47% in 2003 to 88% by 2022–2023.

**Figure 1.**
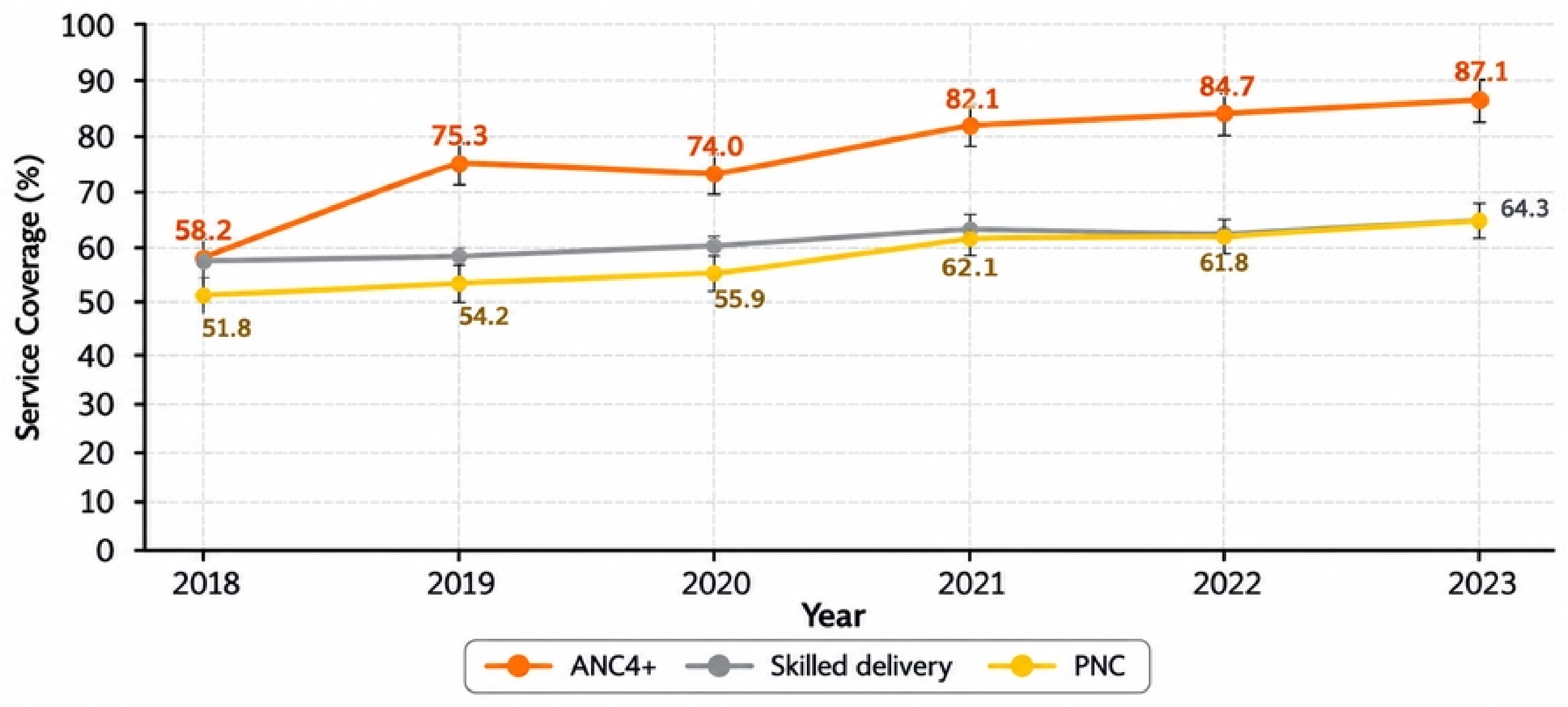
**Figure 1** shows that the proportion of pregnant women completing at least four antenatal care visits and those accessing postnatal care both rose slightly, whereas the proportion receiving skilled delivery care declined.

**Figure 2:**
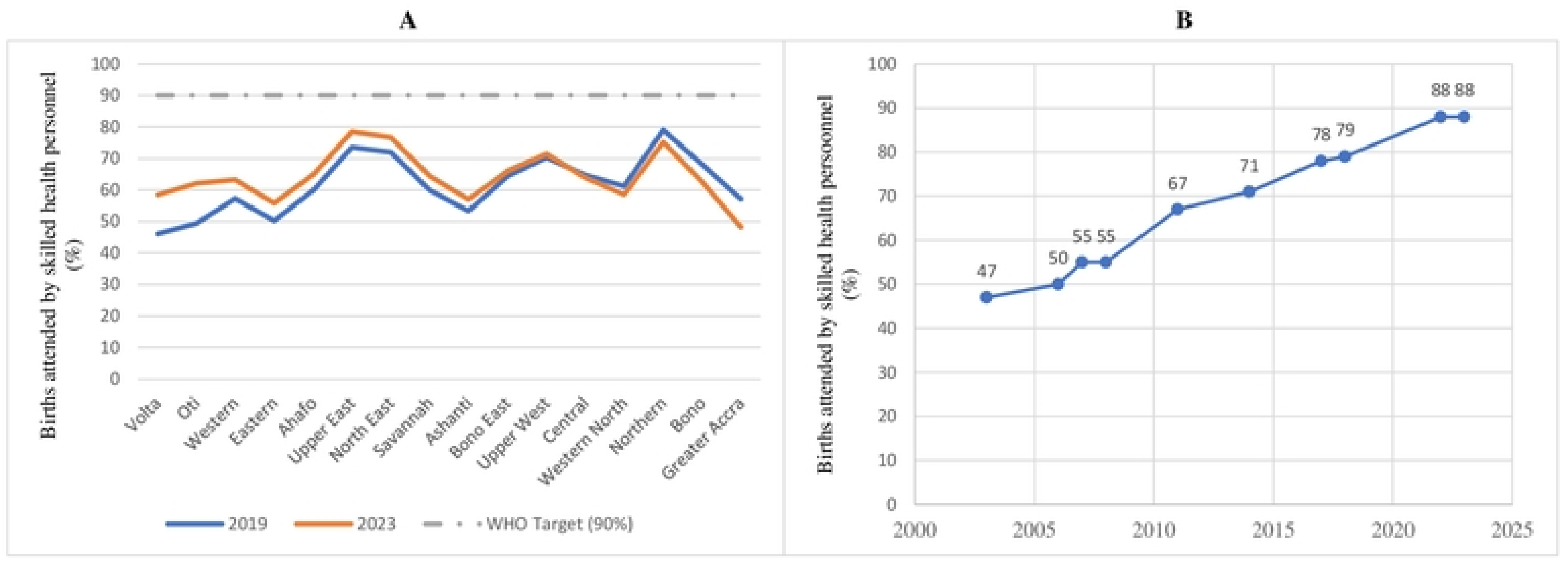
(A) skilled birth attendance by skilled health personnel, 2019 vs 2023, sorted by % change (most improved to the left); **(B)** Trend in national skilled birth attendance coverage (%) in Ghana, 2003– 2023, based on WHO estimates.

**Table 1** shows…skilled birth attendance rose from a national mean of 61.7 in 2019 to a peak of 66.5 in 2021, before declining for two consecutive years to 64.2 by 2023. Regional inequality narrowed alongside this peak (CoV falling from 15.2% in 2019–2020 to a low of 10.8% in 2022) but widened again by 2023 (12.6%).

Skilled birth attendance improved in eleven of sixteen regions (68.75%) between 2019 and 2023 (**Supplementary Table 1)**. Volta recorded the largest relative gain (+26.7%, from 46.1% to 58.4%), followed closely by Oti (+25.7%). Five regions moved against the national trend: Central (-1.4%), Western North (-4.4%), Northern (-4.9%), Bono (-8.1%), and most notably Greater Accra (-15.6%, from 57.1% to 48.2%) - the largest deterioration nationally. Northern region retained the highest absolute coverage nationally in 2023 (75.2%).

**Figure 3:**
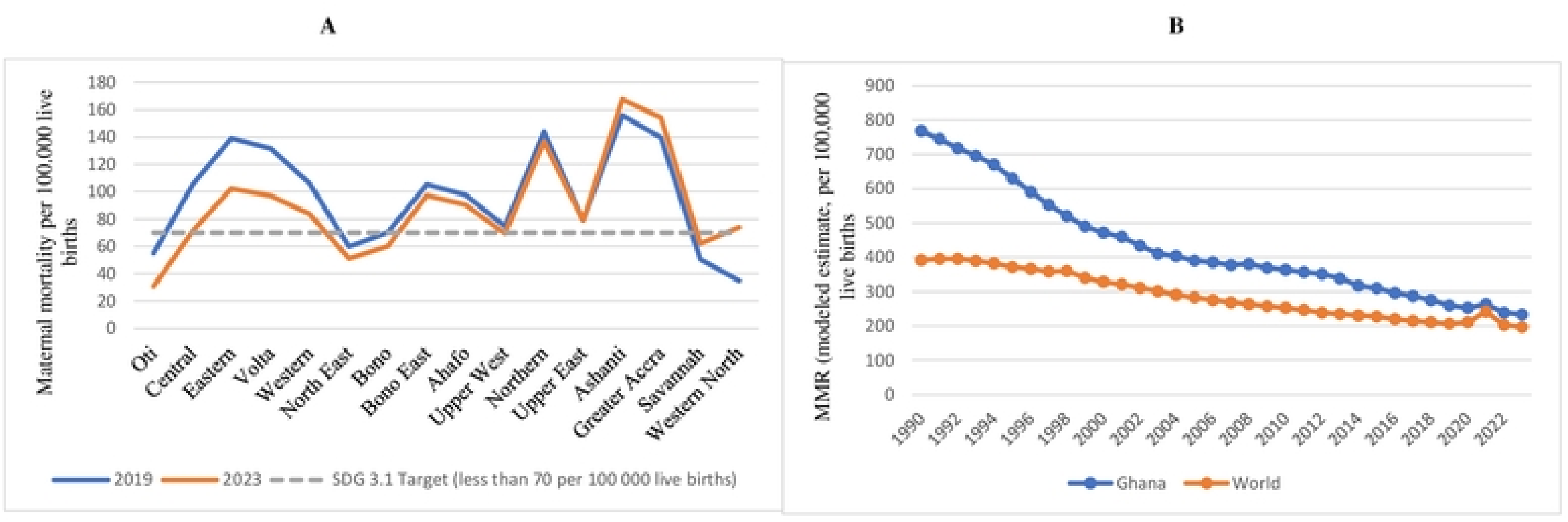
(A) Institutional maternal mortality per 100,000 live births by region, 2019 vs 2013, sorted by % change (most improved to the left); **(B)** WHO modelled estimates show Ghana’s maternal mortality ratio declining substantially from 769 in 1990 to 234 per 100,000 live births by 2023, converging markedly toward, though still exceeding, the world average trajectory over the same period (391→197).

**In Table 2**, institutional maternal mortality shows no consistent downward trend over the five years (96.8 → 93.2 → 95.5 → 81.0 → 89.2 per 100,000 live births).

In **Supplementary Table 2**, maternal mortality declined in twelve of sixteen regions (75.0%) between 2019 and 2023. Oti recorded the largest relative improvement (-44.1%, from 54.9 to 30.7), followed by Central (-32.2%) and Eastern (-26.5%). Four regions moved against the national trend - Ashanti (+7.4%), Greater Accra (+10.4%), Savannah (+23.2%), and most strikingly Western North (+112.2%). Western North’s 2019 value was, notably, the single lowest institutional maternal mortality ratio recorded anywhere in the entire 2019–2023 regional matrix. By 2023, Ashanti (167.5) and Greater Accra (154.2) recorded the highest absolute maternal mortality ratios nationally.

**Figure 4:**
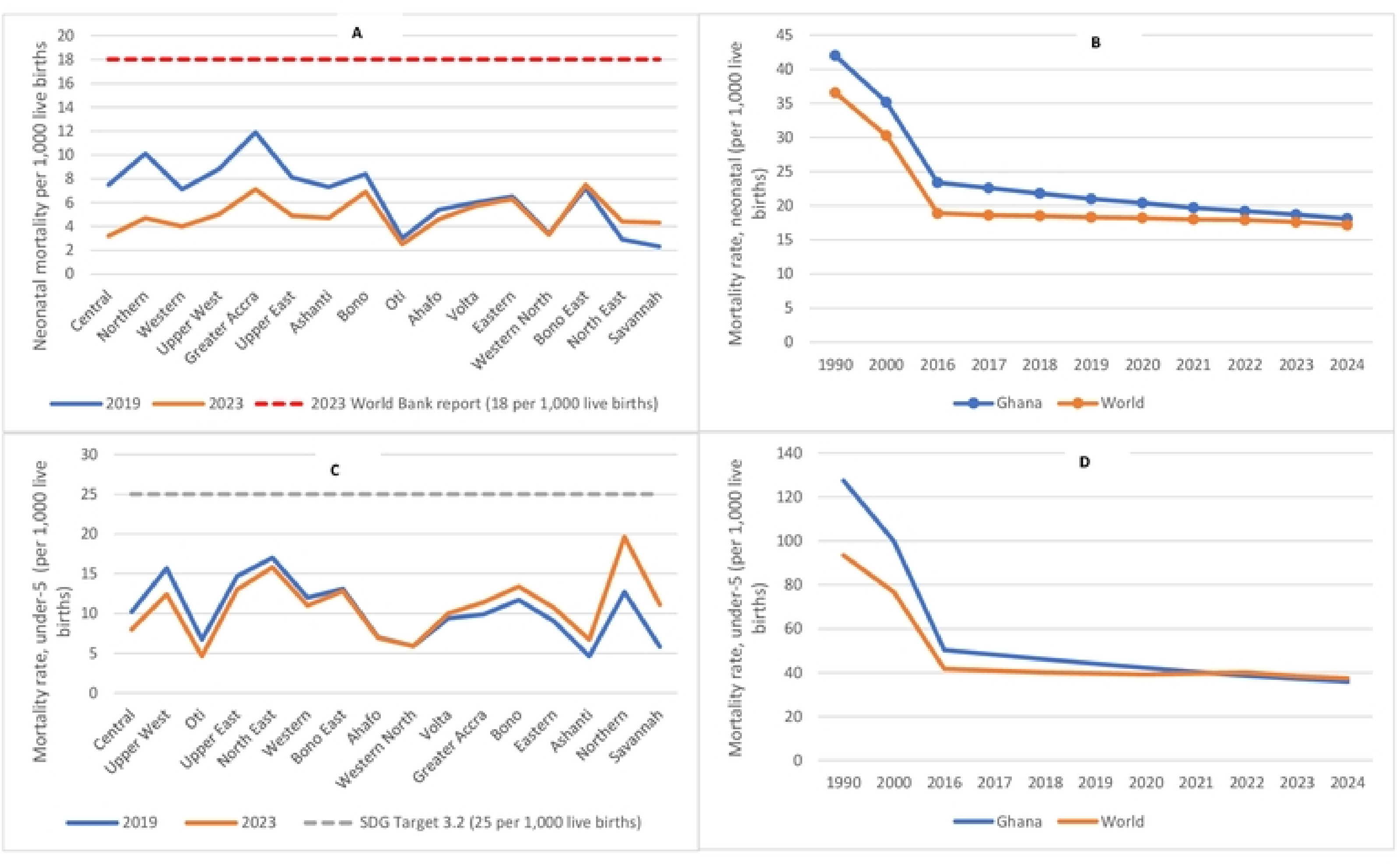
Institutional neonatal and under-5 mortality per 1,000 live births between 2019 and 2023. **(A)** Institutional neonatal mortality per 1,000 live births between 2019 and 2023, sorted by % change (most improved to the left); **(B)** WHO modelled estimates show Ghana’s neonatal mortality rate has improved by 24 deaths per 1,000 live births from 42 in 1990 to 18.1 in 2024. (C) Institutional under-5 mortality per 1,000 live births between 2019 and 2023, sorted by % change (most improved to the left); (D) WHO modelled estimates show Ghana’s under-5 mortality rate has improved by 92 deaths per 1,000 live births from 128 in 1990 to 36 in 2024.

Institutional neonatal mortality declined fairly consistently from 6.62 to 4.94 per 1,000 live births over the five years (**Table 3**). Still, there was persistent CoV of roughly 37-42% in 2019–2022.

Neonatal mortality declined in thirteen of sixteen regions (81.25%) between 2019 and 2023 (**Supplementary Table 3**). Central recorded the largest relative improvement (-57.3%, from 7.5 to 3.2), followed by Northern (-53.5%) and Western (-43.7%). Greater Accra held the highest absolute rate in both 2019 (11.9) and, despite a substantial 40.3% decline, remained the second-highest nationally in 2023 (7.1), indicating persistent excess neonatal mortality risk in the capital region even amid clear improvement. Three regions moved against the national trend: Bono East recorded a marginal increase (+4.2%), while North East (+51.7%) and Savannah (+87.0%) recorded larger relative increases - though both started from, and remained at, comparatively low absolute levels (2.9→4.4 and 2.3→4.3 respectively).

**Table 4** shows… institutional under-5 mortality shows essentially no net improvement over the five years — the mean fluctuates narrowly between 9.79 and 10.83 with no clear directional trend, and 2023 actually ends as the highest mean and widest range (15.0) of the entire series, driven by a maximum (19.6) well above any prior year. There was also consistently high CoV (∼31–36%).

In **Supplementary Table 4,** only eight of sixteen regions (50.0%) recorded a net decline between 2019 and 2023, with Central (−21.6%), Upper West (−21.0%), and Oti (−31.3%, the largest relative improvement) being the leading decliners. One region (Western North) showed no net change (5.9 in both years), and seven regions (43.8%) recorded a net increase. Savannah recorded the largest relative deterioration nationally (+91.4%, nearly doubling from 5.8 to 11.1), while Northern recorded both a substantial relative increase (+54.3%) and the highest absolute rate of any region in any year of the series (19.6 per 1,000 live births in 2023).

**Figure 5:**
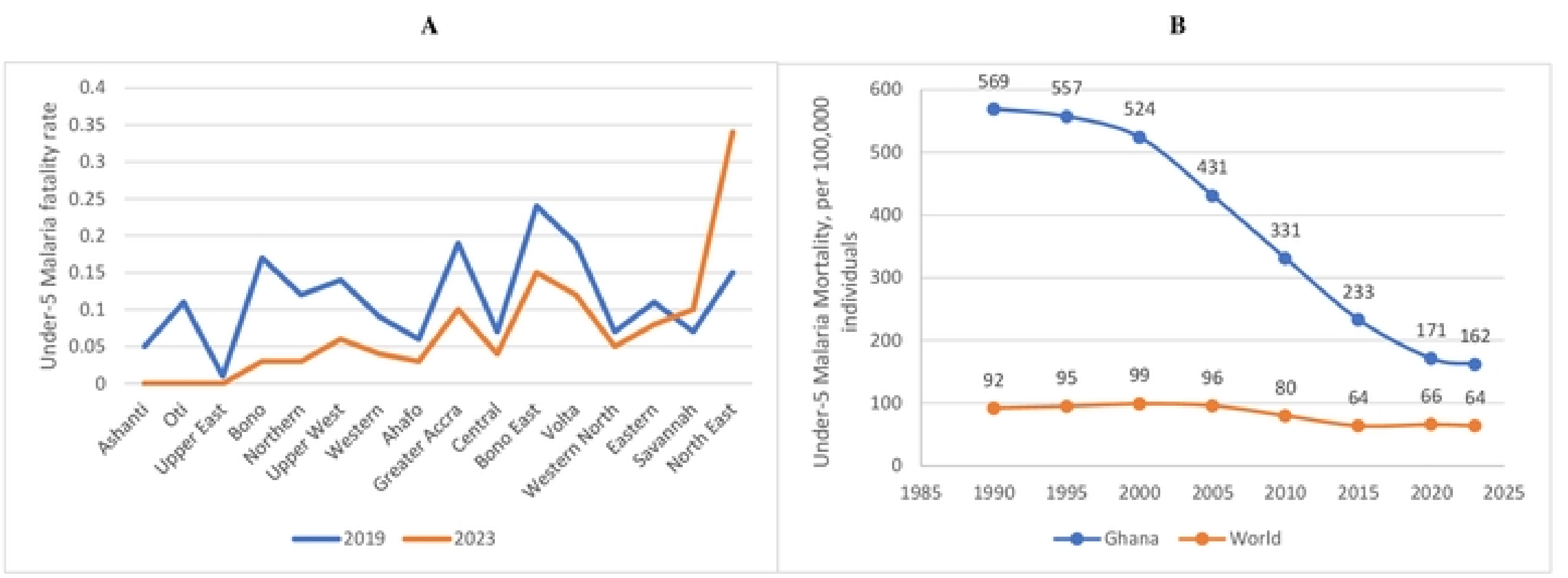
(A) Institutional under-5 malaria fatality rates between 2019 and 2023, sorted by % change (most improved to the left); **(B)** WHO modelled estimates show Ghana’s under-5 malaria fatality rates per 100,000 individuals, has improved by 407 deaths per 1,000 live births from 569 in 1990 to 162 in 2023.

**Table 5** shows the mean institutional malaria under-5 case-fatality rate roughly halved from 2019 (0.12) to 2022-2023 (0.07), but this is undermined by a striking rise in relative dispersion - CoV climbs from 50% in 2019 to 114% by 2023.

Institutional malaria under-5 case-fatality rates declined in fourteen of sixteen regions (87.5%) between 2019 and 2023 (**Supplementary Table 5)**. Three regions - Ashanti, Oti, and Upper East - reached a rate of exactly 0.00 by 2023, representing complete elimination of recorded institutional under-5 malaria deaths, down from 0.05, 0.11, and 0.01 respectively in 2019. Bono recorded the largest absolute improvement among non-zero-endpoint regions, falling from 0.17 to 0.03 (−82.4%). In contrast, two regions moved against the national trend: Savannah rose modestly from 0.07 to 0.10 (+42.9%), while North East recorded both the largest absolute and largest relative deterioration nationally, rising from 0.15 to 0.34 (+126.7%) - a rate roughly 2.3 times higher than the second-worst region (Bono East, 0.15) by 2023.

**Figure 6:**
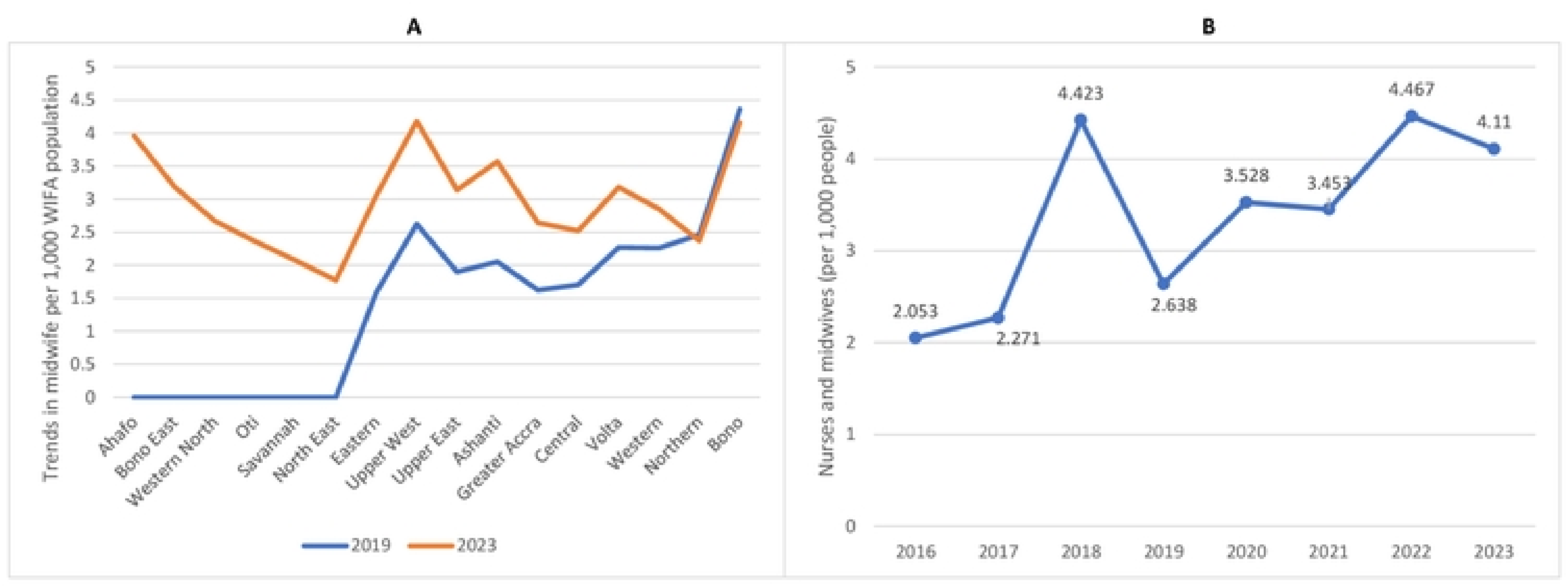
(A) Institutional trends in midwife per 1000 WIFA population between 2019 and 2023, with no data shown for the newly created regions - Ahafo, Bono East, North East, Oti, Savannah, and Western North in 2019; **(B)** WHO modelled estimates show Ghana’s nurses and midwife per 1,000 individuals, increased by **2.06** from 2.05 in 2016 to 4.11 in 2023.

**Table 6** shows… midwife density more than doubled from 2019–2020 (∼1.4) to 2021–2023 (∼2.6–3.1), but the far more striking feature is the collapse in relative dispersion - CoV falls abruptly from ∼91% in 2019– 2020 to ∼24–25% from 2021 onward - a shift too large and too sudden to represent gradual workforce scale-up.

In **Supplementary Table 6,** midwife density per 1,000 WIFA population could not be calculated for six newly created regions - Ahafo, Bono East, North East, Oti, Savannah, and Western North - prior to 2021, as these regions were only formally inaugurated in December 2018 and had not yet been disaggregated in the Ministry’s reporting architecture. Among regions with a non-zero 2019 baseline, Eastern recorded the largest relative gain (+93.0%, from 1.58 to 3.05), followed by Ashanti (+74.1%) and Upper East (+65.3%). Only two regions moved against the national trend: Northern (−3.7%) and Bono (−4.6%) both recorded marginal declines, though Bono retained the highest absolute midwife density nationally throughout the study period (4.36 in 2019; 4.16 in 2023), meaning its small decline reflects erosion from an already-strong position rather than a service gap. By 2023, Upper West (4.18) and Bono (4.16) led all regions, while North East (1.77) remained the lowest.

**Figure 7:**
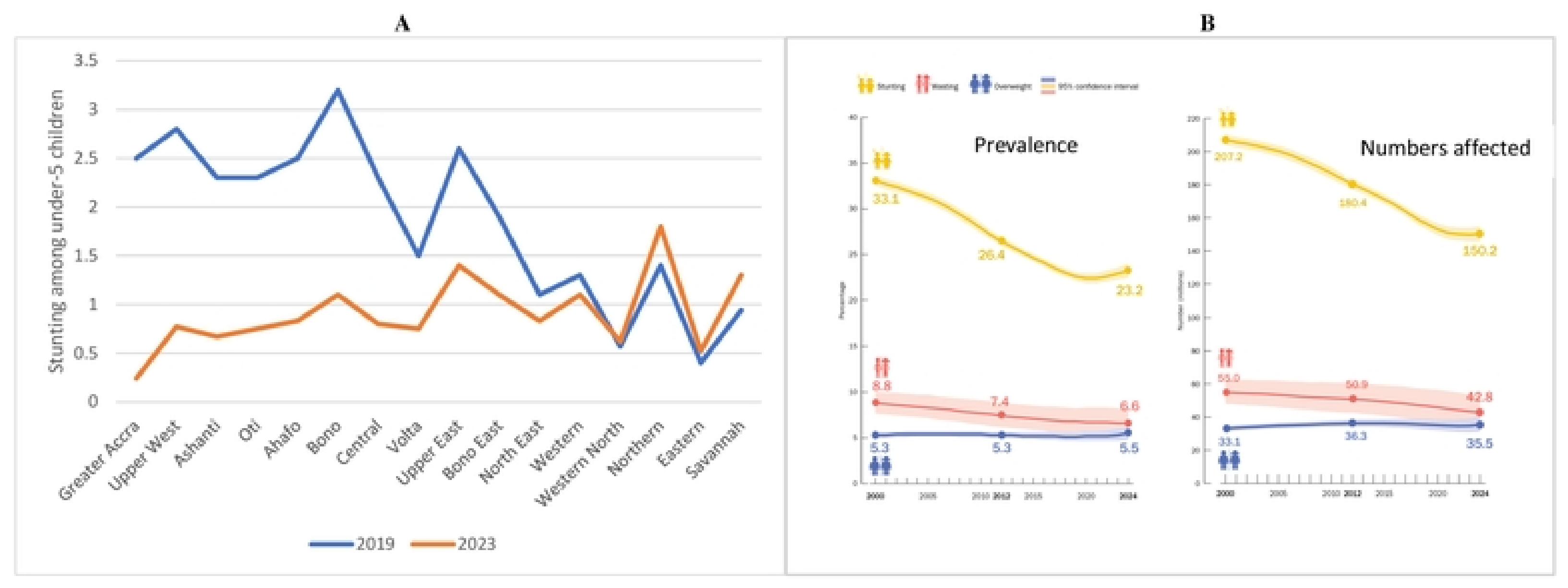
(A) Institutional report of stunting among under-5 children between 2019 and 2023, sorted by % change (most improved to the left); **(B)** <u>WHO modelled estimates</u> show prevalence and number (millions) of children under-5 children affected by stunting, wasting, and overweight global, 2000-2024

Stunting shows a clear and sustained decline across all five years, with the mean falling by more than half from 1.85 in 2019 to 0.91 by 2023 (**Table 7**). CoV bounces between roughly 34% and 53% with no clear trend.

As evidenced in **Supplementary Table 7**, twelve of the sixteen regions (75%) recorded genuine improvement over the period, led by Greater Accra (-90.4%, from 2.5 to 0.24), Upper West (-72.5%), and Ashanti (-70.9%). In contrast, four regions (25%) recorded a net increase: Savannah (+38.3%), Eastern (+30.0%), Northern (+28.6%), and Western North (+8.8%) each recorded higher values in 2023 than in 2019. Notably, Northern - one of the four deteriorating regions - held the highest value nationally by 2023 (1.8), while Greater Accra, the most improved region, recorded the lowest (0.24). The coefficient of variation across regions fell from 45.40% in 2019 to a low of 33.62% in 2021, before rising again to 41.76% by 2023.

## Discussion

In this study, we compared Ghana’s 2019–2023 Holistic Assessment Report indicators for Policy Objective Two with the corresponding WHO and inter-agency global estimates for the same period, where available. Our findings are discussed below:

### Maternal healthcare service and Skilled birth attendance

Our findings demonstrate marginal gains in antenatal (≥4 visits) and postnatal care coverage but a concurrent decline in skilled delivery. While the improvement was attributed to a host of policy interventions, skilled delivery decline was linked to a drop in midwives between 2022-2023, coupled with poor documentation [6]. However, the absence of region-disaggregated maternal health service data precluded any assessment of equitable access to care. Furthermore, the report on maternal healthcare service appears limited. Importantly, the report omits information on diagnostic services, particularly obstetrics ultrasound and laboratory provision. These services and screenings form a core part of the WHO antenatal monitoring framework to detect and manage potential complications early. The WHO antenatal monitoring framework includes a specific indicator: “Percentage of pregnant women with an ultrasound scan before 24 weeks” [8]. The World Health Organisation also stipulates that a robust monitoring and evaluation framework should ensure the availability of a core set of high-quality data (i.e., reason for ultrasound [screening versus diagnostic], gestational age at examination, and appropriate referral and management), and national-level commitment to assessing the care environment and ultrasound equipment availability [9]. Similarly, the World Health Organization [10], through its Global Guidance on the Elimination of Mother-to-Child Transmission (EMTCT), requires a national summary of the types of laboratory tests used for HIV, syphilis and hepatitis B virus (HBV) and the schedule for maternal testing at antenatal care (and postpartum, if relevant) and infant testing after delivery. Without specifying and including these data, the bottlenecks surrounding maternal health service may not be well-identified for tactful intervention.

When we analysed the data on skilled birth attendance by skilled health personnel, we observed a rise from 61.7% in 2019 to a 2021 peak of 66.5%, followed by a two-year decline to 64.2%. Regionally, none of them approached the WHO-recommended 90% threshold, including the best performer in 2023 at 78.5% (Upper East). This trajectory falls short of the coverage the WHO considers necessary to meaningfully avert intrapartum-related mortality [11]. But overall, there seems to be an improvement in Ghana’s skilled birth attendance coverage, given WHO’s estimates demonstrating a steady rise from 47% in 2003 to 88% by 2022–2023. This trajectory compares with the WHO global estimates reported for three reference years - 62% in 2000, 69% in 2010, and 83% in 2019 [12].

### Maternal, neonatal, and under-5 mortality, and malaria under-5 case fatality rate mortality

Ghana’s institutional maternal mortality trajectory reveals a stagnation that national aggregates alone cannot adequately convey. Falling between 96.8 and 81.0 per 100,000 live births across five years, without sustained decline, the country remains far from the SDG 3.1 target of fewer than 70 maternal deaths per 100,000 live births by 2030, let alone the single-digit ratios achieved by high-resource health systems [13]. Twelve of sixteen regions improved while four deteriorated substantially exposing a fragmented rather than systemic gain. Elevated maternal mortality was found in regions with higher-level facilities, particularly Greater Accra and Ashanti. This shortfall was linked to poor relationship between higher-level and lower-level facilities, resulting in delayed transfer of complicated cases [14] but this was asserted rather than evidenced in the report. Importantly, no referral-timing, case-mix, or complication-severity data were presented. Comparatively, Northern region, which is both severely underserved and significantly poor recorded a steady four-year decline demonstrating that meaningful improvement was achievable. The most striking was Western North’s reversal, the region held the nationally lowest maternal mortality ratio in 2019, only to see it more than double (+112.2%) by 2023. This may warrant further investigation, given the region’s vulnerability to environmental degradation due to “galamsey”, the local Ghanaian term for illegal, unregulated small-scale gold mining.

Our findings also reveal that Ghana’s institutional neonatal mortality trend offers cautious grounds for optimism, wherein we observed a consistent decline from 6.62 to 4.94 per 1,000 live births between 2019 and 2023. Notably, thirteen of sixteen regions demonstrated an improvement. This trajectory, if sustained, moves Ghana incrementally closer to the SDG 3.2 target of ≤12 neonatal deaths per 1,000 live births nationally. WHO modelled estimates shows that Ghana’s neonatal mortality rate has improved by 24 deaths per 1,000 live births from 42 in 1990 to 24 in 2024. Our findings pinpoint Central, Northern, and Western regions drove the most substantial gains, exceeding 40% relative reduction each, a pattern worth interrogating for transferable practice rather than treating as incidental. Like maternal health service, studies [15,16] have linked these gains to several government interventions including the free maternal healthcare alongside the Ghana Child Health Policy and Child Health Strategy, Ghana Essential Health Intervention Project and Community-based Health Planning and Services (CHPS).

Unlike neonatal mortality which declined steadily, our analysis of under-5 mortality showed no net national improvement, oscillating narrowly between 9.79 and 10.83 per 1,000 live births, with 2023 recording both the highest mean and widest regional range of the entire series. This stagnation places Ghana’s under-5 progress well short of the SDG 3.2 target of ≤25 deaths per 1,000 live births, and more importantly, suggests the country has plateaued rather than continued advancing toward it [1]. The near-even split between improving and worsening regions, eight declining against seven worsening (**Supplementary Table 4**), indicates this is not a uniform national plateau but two divergent sub-national trajectories operating simultaneously. However, according to the WHO estimates, Ghana’s under-5 mortality rate has decreased by 92 deaths per 1,000 live births, from 128 in 1990 to 36 in 2024, representing an approximate 71.9% reduction over the period. The global leading causes of death for children under 5 include pre-term birth complications, infectious diseases, including acute respiratory infections, diarrhoea, and malaria, along with birth asphyxia and trauma and congenital anomalies [17]. This is consistent with studies reported in Ghana that have partly attributed under-5 mortality to respiratory distress, prematurity, sepsis [18], malaria, diarrhoeal diseases, respiratory infections, and malnutrition [19] with antenatal care coverage reported to be the most influential determinant of mortality risk [20]. Northern region’s trajectory is especially instructive, having posted early gains in maternal and neonatal indicators, it nonetheless recorded the highest absolute under-5 mortality rate of any region in any year (19.6 in 2023). Importantly, our findings highlight that survival gains achieved during the neonatal period are not being sustained through early childhood.

Furthermore, we found that Ghana’s institutional malaria under-5 case-fatality rate roughly halved nationally between 2019 and 2023, and 14 of 16 regions declined, with Ashanti, Oti, and Upper East reaching complete elimination of recorded deaths. This compares with WHO estimates which shows that Ghana’s malaria-related under-5 mortality rate has decreased by 407 deaths per 1,000 live births, from 569 in 1990 to 162 in 2023, representing an approximate 71.5% reduction over the period. WHO’s malaria case-management guidelines emphasised prompt diagnosis and treatment as central to reducing childhood malaria mortality [21], and it appears Ghana has been keeping with this practice. However, national averages mask a troubling divergence, where relative dispersion more than doubled. For instance, North East region’s trajectory was most alarming, rising 126.7% to become 2.3 times higher than the next-worst region.

### Trends in midwife per 1000 WIFA population

Our findings demonstrate Ghana’s rise in reported midwife density between 2019 and 2021 plausibly reflecting genuine gains from the country’s well-documented, decade-long scale-up in nurse and midwifery training output. Among regions with comparable baselines, Eastern, Ashanti, and Upper East posted genuine gains. This appears to corroborate the WHO estimates which showed that Ghana’s nursing and midwifery workforce density increased by 2.06 nurses and midwives per 1,000 population, from 2.05 in 2016 to 4.11 in 2023, representing an approximate 100.5% increase over the period. Indeed, between 2008 and 2018, nurse and midwife numbers in the public sector increased 370%, a result linked to Ghana’s UHC and SDG 3 progress [22]. However, the unusually abrupt collapse in regional dispersion over the same window (∼91% to ∼24%) is larger and more sudden than a gradual training pipeline alone would typically produce. It is likely that the workforce increase may have been compounded by, and partly obscured by, the simultaneous first-time disaggregation of six newly created regions into the reporting system. But comparatively, despite the national increase, this is still way below that reported in developed countries [23]. Therefore, investment in midwives’ education may be necessary to meet about 90% of the need for essential sexual, reproductive, maternal, newborn and adolescent health interventions across the life course [24, 25].

### Stunting among children under-5 years

Our study showed that stunting among children under-5 demonstrated the most consistent improvement of any indicator, declining more than 50% from 1.85 in 2019 to 0.91 by 2023 without a single yearly reversal. This trajectory stands in notable contrast to the broader sub-Saharan African trend, where the absolute number of stunted children continues to rise in both East and Southern Africa and West and Central Africa [26]. Set against the recent WHO’s Global Nutrition Target for maternal, infant, and young child nutrition, and calling for a 40% reduction in stunting prevalence, Ghana’s decline already exceeds this benchmark nationally [27]. This matters beyond the indicator itself as stunting disrupts early developing cognitive systems, particularly visual working memory and attention [28], and functions as both a marker and a driver of heightened vulnerability to childhood infection and mortality [29,30]. Yet the uniform decline observed in the national average was not accompanied by any corresponding narrowing of regional inequality. Twelve of sixteen regions improved substantially, led by Greater Accra (-90.4%), while four regions, including Northern and Savannah, moved in the opposite direction. This divergence between a favourable national average and persistent regional disparity exposes a broader tension in SDG monitoring.

### Conclusion and Recommendation

This study set out to determine whether Ghana’s national progress toward SDG 3 reflects a uniform reality or an aggregated illusion. The omission of diagnostic services, particularly obstetric ultrasound and laboratory investigations, from Ghana’s national reporting framework highlights an important gap in the monitoring and evaluation of antenatal care provision. These services are integral to the WHO antenatal care recommendations, supporting the early identification, timely diagnosis and appropriate management of pregnancy-related complications. Strengthening their availability, accessibility and systematic inclusion in national health reporting is therefore essential to improving maternal and foetal health outcomes. Further, our observation reveals that institutional data substantially understate Ghana’s true maternal mortality burden relative to WHO’s modelled estimates, regional divergence pervades nearly every indicator examined. We recommend that Ghana’s Ministry of Health formally adopt regional disaggregation as the primary unit of SDG 3 reporting, with explicit mechanisms to flag divergent regions in real time rather than retrospectively. In addition, reconciling institutional and WHO-modelled mortality estimates should become routine practice, supported by strengthened community-level death surveillance. Data quality audits should prioritise the six administratively new regions to separate genuine service gaps from reporting artefacts.

## Data Availability

No data was generated by this study. The following existing data source was used: https://moh.gov.gh/wp-content/uploads/2025/01/2023-HOLISTIC-ASSESSMENT-REPORT.pdf

